# Occupational stress and coping mechanisms among health workers in Oda, Ghana: A mixed-method study

**DOI:** 10.64898/2026.11.30.26369253

**Authors:** Vivian Owusu Yeboah, Isaac Yaw Massey, Joyce Osei Pokuaa, Moses Yeboah Addo, Barbara Kobi Kyei, Mohammed Badawi Seidu, Charlotte A.T. Adu, Augustine Yeboah

**Affiliations:** Catholic University of Ghana, Fiapre-Sunyani School of Public Health and Allied Sciences; Kwame Nkrumah University of Science and Technology (KNUST), Kumasi, Ghana; Kumasi Centre for Collaborative Research in Tropical Medicine (KCCR), Kumasi, Ghana; Ghana Ports & Harbours Authority Hospital, Takoradi, Ghana; Community Health Nursing Training College, Akim Oda, Ghana; Komfo Anokye Teaching Hospital (KATH), Kumasi, Ghana

**Keywords:** Occupational stress, health workers, coping mechanisms, psychosocial work environment, mixed methods, Ghana

## Abstract

Occupational stress among health workers can compromise staff well-being and healthcare delivery. Yet, the role of coping in shaping responses to workplace stressors in municipal healthcare settings in Ghana remains poorly understood. This study examined the associations of task-related demands and psychosocial working conditions with occupational stress among health workers in Oda, Eastern Region, Ghana, and assessed whether coping mechanisms moderated these relationships. In this sequential explanatory mixed-methods study, we combined a cross-sectional survey of 531 health workers with semi-structured interviews involving 15 purposively selected health professionals. Questionnaire data were analysed using Pearson correlations, hierarchical multiple regression, and mean-centred interaction models. Interview data were analysed thematically and integrated with the quantitative findings. The survey response rate was 84.6%, of which 64.0% of respondents were female, and 86.1% were either nurses or midwives. Mean occupational stress was 2.83 (SD 1.23) on a seven-point scale. Structural/task-related factors (r = 0.808; adjusted β = 0.792) and adverse psychosocial factors (r = 0.744; adjusted β = 0.730) were positively associated with stress (all p < 0.001). Coping interactions were negative for structural/task-related factors (β = −0.168; ΔR² = 0.019) and psychosocial factors (β = −0.152; ΔR² = 0.023; both p < 0.001). Interviews described workload, extended hours, resource shortages, weak support, and isolation, as well as planning, support-seeking, prayer, and emotional regulation. This study showed that workplace demands and adverse psychosocial conditions were significantly associated with occupational stress. Negative coping interactions were consistent with partial buffering, although the cross-sectional design precludes causal conclusions. Organisational improvements and accessible staff support warrant equal consideration.

## Introduction

Healthcare work combines clinical responsibility, time-sensitive decisions and sustained interpersonal demands. Where staffing, equipment and supervisory support are limited, these demands may exceed workers’ perceived resources. Evidence from Ghana links occupational stress with workload, psychological working conditions and the quality of workplace support [1,2]. Understanding these relationships at the Municipal level matters for service organisation and workforce wellbeing.

Structural and task-related demands include workload, work pace, long hours, complex responsibilities, resource inadequacy, and limited schedule control. Psychosocial conditions include interpersonal conflict, emotional demands, inadequate support, work-life interference, and isolation. These domains overlap in practice, but distinguishing them can clarify whether organisational responses should address the arrangement of work, the relational environment, or both. Ghanaian studies have described work overload, unfavourable shifts, poor logistics and strained workplace relationships, with variation between facilities [3,4].

The job demand-control model links strain to demanding work combined with restricted decision latitude [5]. The transactional theory of stress and coping additionally emphasises how people appraise demands and the resources available to manage them [6]. These perspectives suggest that coping may change the strength of the association between workplace stressors and experienced stress. However, describing coping strategies or finding a direct association with stress does not establish moderation; thus, an interaction between the stressor and coping must be examined.

Previous Ghanaian evidence identifies time management, diversional activities, and support from family and colleagues as coping responses [3,4]. Less is established about whether a composite coping measure moderates separate structural/task-related and psychosocial stress pathways in a municipal workforce.

In this sequential explanatory mixed-methods study, we surveyed health workers and professionals to examine associations between job demands and adverse psychosocial conditions with occupational stress and established whether coping moderated these relationships.

## Methods

### Study design and setting

A sequential explanatory mixed-methods design was used, with a cross-sectional questionnaire phase followed by qualitative interviews. The study was conducted between 1^st^ March 2026 and 31^st^ July 2026. The study involved health workers employed through Oda Government Hospital and the Municipal Health Directorate in the Birim Central Municipality, Eastern Region, Ghana. The qualitative phase sought explanations for the quantitative relationships, with integration at the interpretation stage [7].

### Participants and recruitment

Administrative staff lists identified a target population of 628 health workers. A census approach invited eligible, actively employed staff, including nurses, midwives, physician assistants, doctors, pharmacy staff, and other health cadres. Staff who had retired, resigned, or were on prolonged leave, and those who declined consent, were excluded. The survey retained 531 valid questionnaires, corresponding to a response rate of 84.6%.

Fifteen health professionals were purposively selected for interviews. They comprised senior nursing officers, physician assistants, pharmacists, doctors, and midwives, with a year to 20 years of experience.

The Catholic University of Ghana Ethics Review Board under protocol *CUG-ERB002/24/11-PG* reviewed the study and raised no objections to its conduct. Participants received study information and provided informed consent. Participation was voluntary, withdrawal carried no penalty, and questionnaire records and interview transcripts were anonymised and stored securely.

### Questionnaire and measures

A self-administered questionnaire was distributed through Google Forms. It collected demographic information and measured occupational stress using 11 items, structural/task-related factors using 10 items, and psychosocial factors using 10 items. These three scales used seven-point response options. Ten coping items used a five-point frequency scale from never to always. Items were adapted from existing stress, work-demand, and coping literature [5,6,8,9].

Task-related items covered workload, pace, time pressure, complexity, resources, extended hours, role demands, exhaustion, and schedule control. Psychosocial items addressed collegial and supervisory support, conflict, emotional demands, work-life interference, family support, counselling access, and isolation. Coping included planning, support-seeking, breaks, exercise, spiritual responses, avoidance, counselling, positive reframing, and distraction. Positively worded work and psychosocial items were reverse-scored before composite scores were calculated. Higher scores represented greater stress, more adverse workplace conditions, or more frequent coping, respectively.

### Interviews and qualitative analysis

Semi-structured interviews explored workplace demands, psychosocial conditions, coping responses, and perceived reasons for differences in stress. Interviews lasted 30 minutes, were audio-recorded with consent and transcribed verbatim. Transcripts were checked against recordings, anonymised, and organised using QDA Miner. Thematic content analysis compared codes and patterns across transcripts with an audit trail documenting coding decisions. Themes were mapped to the quantitative findings at interpretation.

### Statistical analysis

Analyses were conducted using R version 4.6.2 [10]. Records were screened for duplicates, out-of-range values, inconsistencies, and missing data. Complete-case analysis was used without imputation. Frequencies and percentages described categorical variables, and means and standard deviations summarised composite scores. Pearson correlations assessed bivariate relationships.

Separate hierarchical regressions assessed task-related and psychosocial factors after demographic adjustment. Moderation models entered demographic controls, mean-centred stressor and coping terms, and then their interaction [11]. Negative interactions were interpreted as associations consistent with buffering. Tests were two-tailed with p < 0.05.

## Results

### The survey predominantly represented nurses and midwives

Of 531 respondents, 340 (64.0%) were female, 480 (90.4%) were younger than 40 years, and 416 (78.4%) had ten years or less of professional experience. Nurses accounted for 395 (74.4%) respondents and midwives for 62 (11.7%). Pharmacists, doctors, and other cadres comprised 19 (3.6%), 10 (1.9%), and 45 (8.4%), respectively (Table 1).

**Table 1:** Characteristics of survey participants.

| **Variable** | **Main categories** | **Frequency** | **Percent (%)** |
|---|---|---|---|
| **Gender** | Male | 191 | 36.0 |
|  | Female | 340 | 64.0 |
| **Age group** | Less than 30 years | 229 | 43.1 |
|  | 30-39 years | 251 | 47.3 |
|  | 40 years and above | 51 | 9.6 |
| **Job title** | Nurse | 395 | 74.4 |
|  | Midwife | 62 | 11.7 |
|  | Pharmacist | 19 | 3.6 |
|  | Medical Doctor | 10 | 1.9 |
|  | Other cadres | 45 | 8.4 |
| **Years of experience** | Less than 5 years | 232 | 43.7 |
|  | 5-10 years | 184 | 34.7 |
|  | 11 years and above | 115 | 21.7 |
| **Educational attainment** | Certificate | 200 | 37.7 |
|  | Diploma | 224 | 42.2 |
|  | Bachelor's degree and above | 93 | 17.5 |
|  | Other | 14 | 2.6 |

N = 531.

### The adapted scales showed high internal consistency

Mean occupational stress was 2.83 (SD 1.23), compared with 2.79 (SD 1.07) for structural/task-related factors and 2.47 (SD 0.78) for adverse psychosocial conditions. Cronbach’s alpha was 0.927 for occupational stress, 0.887 for structural/task-related factors, 0.889 for psychosocial factors, and 0.856 for coping. The psychosocial reliability estimate used 525 cases; the remaining scales used 531 (Table 2). These coefficients describe internal consistency.

**Table 2:** Internal consistency of the study scales.

| **Scale** | **Number of items** | **N of cases** | **Cronbach alpha** | **Interpretation** |
|---|---|---|---|---|
| **Occupational stress** | 11 | 531 | 0.927 | Excellent |
| **Work-related factors** | 10 | 531 | 0.887 | Good |
| **Psychosocial factors** | 10 | 525 | 0.889 | Good |
| **Coping mechanisms** | 10 | 531 | 0.856 | Good |

### Structural and task-related demands were strongly associated with stress

Task-related factors correlated positively with occupational stress (r = 0.808, *p* < 0.001). Demographic controls explained 7.5% of the variance. Adding the work-factor score increased total R² to 0.657, with reported ΔR² = 0.583 and ΔF = 891.259 (*p* < 0.001). The standardised coefficient was β = 0.792 (*p* < 0.001; Table 3).

**Table 3:** Associations of workplace domains with occupational stress.

| **Domain** | **r** | **Adjusted β** | **R<sup>2</sup>** | **ΔR<sup>2</sup>** |
|---|---|---|---|---|
| **Structural and task-related** | 0.808 | 0.792 | 0.657 | 0.583 |
| **Psychosocial** | 0.744 | 0.730 | 0.558 | 0.483 |

All task-related items correlated positively with stress. Limited schedule control showed the largest coefficient (r = 0.720), followed by regularly handling complex problems (r = 0.696), working rapidly to meet deadlines (r = 0.608), inadequate resources (r = 0.600), and responsibilities beyond the job description (r = 0.595).

Interviews described excessive patient volume, simultaneous duties, long shifts, inadequate equipment, and role overextension (Table 4). Item-level descriptive statistics and correlations are retained in S1 Table.

**Table 4:** Qualitative themes explaining workplace stress.

| **Main theme** | **Sub-themes** | **Meaning for occupational stress** |
|---|---|---|
| Excessive workload and patient volume | High patient-to-staff ratio; multitasking across roles | Workers experienced pressure from heavy patient load and simultaneous duties. |
| Extended hours and shift conditions | Overtime; long shifts; 24-hour rural duty | Long and irregular work periods reduced rest and increased fatigue. |
| Resource and equipment inadequacy | Shortage of supplies; poor infrastructure | Lack of logistics made care delivery more difficult and emotionally stressful. |
| Role overextension | Duties beyond job description; administrative burden | Workers felt stretched beyond their professional roles. |
| Interpersonal relationships | Collegial conflict; information withholding | Poor workplace relationships reduced support and increased stress. |
| Supervision and communication | Weak feedback; demoralizing communication | Workers felt unsupported and undervalued. |
| Career and recognition barriers | Study-leave denial; delayed promotion; limited recognition | Perceived unfairness reduced motivation and increased frustration. |
| Work-life imbalance and isolation | Family interference; rural professional isolation | Work demands affected personal life and reduced emotional support. |

### Adverse psychosocial conditions were associated with stress

The psychosocial score correlated positively with occupational stress (r = 0.744, *p* < 0.001). In the separate adjusted model, adding psychosocial factors increased R² from 0.075 to 0.558 (ΔR² = 0.483; ΔF = 571.887, *p* < 0.001). The standardised coefficient was β = 0.730 (*p* < 0.001; Table 3).

Workplace isolation had the strongest psychosocial item-level correlation (r = 0.642). Other prominent associations involved limited emotional support from colleagues (r = 0.589), limited collegial support (r = 0.574), interference with personal life (r = 0.557), and limited counselling access (r = 0.551). All psychosocial item correlations were positive and significant at *p* < 0.01. Interviews described conflict, information withholding, weak feedback, demoralising communication, career barriers, inadequate recognition, and work-life imbalance. S2 Table presents the complete item-level results.

### Negative coping interactions were consistent with partial buffering

For Task-related factors, the stressor-by-coping interaction was negative (β = −0.168, *p* < 0.001). Including the interaction increased R² from 0.694 to 0.713 (ΔR² = 0.019). The final model retained a positive stressor coefficient (β = 0.601) and a negative coping coefficient (β = −0.277; both *p* < 0.001). For psychosocial factors, the interaction was similarly negative (β = −0.152, *p* < 0.001), increasing R² from 0.602 to 0.625 (ΔR² = 0.023). The corresponding main-effect coefficients were β = 0.468 for psychosocial factors and β = −0.348 for coping (both *p* < 0.001; Table 5).

**Table 5:** Final coping moderation models.

| **Stressor domain** | **Stressor β** | **Coping β** | **Interaction β** | **Final R<sup>2</sup>** | **ΔR<sup>2</sup>** |
|---|---|---|---|---|---|
| **Structural and task-related** | 0.601 | −0.277 | −0.168 | 0.713 | 0.019 |
| **Psychosocial** | 0.468 | −0.348 | −0.152 | 0.625 | 0.023 |

The negative interactions indicate that the estimated positive stressor–stress association weakened at higher coping scores. Participants described planning, prioritisation, teamwork, assistance-seeking, prayer, positive reframing, family support, and emotional regulation.

## Discussion

This mixed-methods study identified strong positive associations of both task-related demands and adverse psychosocial conditions with occupational stress among health workers in Oda. Negative interactions between coping and each stressor domain were consistent with partial buffering. Interviews situated these patterns within workload, extended hours, resource shortages, strained relationships, and isolation, while describing practical, social, and emotional responses to pressure. Together, the findings point to workplace organisation and support as relevant targets alongside individual coping resources.

The task-related association agrees with Ghanaian evidence linking workload and working conditions to occupational stress [1,2]. Interview accounts from Ho, the capital of the Volta Region in Ghana, similarly identified overload, unfavourable schedules, low staff strength and logistical constraints [3]. In the present study, schedule control and task complexity had the largest item-level correlations. These observations suggest that the capacity to influence work organisation and obtain support for difficult tasks may be as relevant as the overall volume of work.

The task demand-control perspective offers one explanation: demanding work may be difficult when workers have limited discretion over its timing and execution [5].

Resource shortages may compound this difficulty by requiring improvisation or delaying tasks. However, the correlations do not isolate the independent effects of schedule control, complexity, or resources.

Psychosocial conditions remained strongly associated with stress in their separate demographic-adjusted model. The prominence of isolation and collegial support is consistent with evidence from Salaga and comparative Ghanaian hospital research emphasising supervision, relationships and professional development [1,4]. The interviews extend this pattern by describing information withholding, demoralising communication and limited recognition. These experiences may affect how workers appraise demands and whether they perceive assistance as available.

Structural and psychosocial conditions should nevertheless be interpreted as related domains. Long shifts can interfere with family life, while resource constraints can intensify conflict within teams. The larger R² in the structural/task model does not demonstrate that structural factors are inherently more important or explain variance independently of psychosocial conditions. Both models use self-reported composites, and their relative contributions would require joint modelling, examination of collinearity, and stronger evidence of discriminant validity.

The coping interactions add a distinct finding beyond describing frequently used strategies. Their negative direction is compatible with the transactional theory, in which appraisal and perceived resources influence the experience of stress [6]. Planning may help workers prioritise tasks, and trusted colleagues may provide practical assistance or emotional reassurance. Ghanaian qualitative and comparative research also describes time management and social support among coping responses [3,4].

The increments attributable to the interactions were modest: 1.9 and 2.3 percentage points of explained variance. They support investigating coping as a complementary resource, while leaving substantial associations between adverse conditions and stress.

A composite containing practical, spiritual, social, and avoidant responses cannot identify the effectiveness of any single strategy. Nor does the cross-sectional interaction demonstrate that teaching coping skills would reduce stress.

For municipal management, the findings support reviewing staffing allocation, rosters, recurring resource gaps, and responsibilities that extend beyond formal roles. Regular supervisory feedback, clear communication, confidential counselling pathways, and peer support may address the relational conditions described in interviews. Coping support could include planning and support-seeking skills, with attention to staff preferences.

In conclusion, occupational stress in this municipal workforce was associated with both task-related demands and adverse psychosocial conditions. Higher coping scores were associated with weaker stressor–stress relationships, consistent with partial buffering. Improving the organisation of work and the availability of interpersonal and professional support, while evaluating coping interventions prospectively, offers a reasonable direction for further research and service planning.

## Declarations

### Ethical approval and Consent to participate

Ethical approval was obtained through the Catholic University of Ghana with Protocol ID CUG-ERB002/24/11-PG, with approval from participating institutions. Written informed consent was obtained from all participants.

## Data Availability

The dataset and questionnaire may be made available from the corresponding author on request, subject to institutional approvals.

**Clinical trial number**: not applicable.

## Consent to publish

Not applicable

## Author’s contributions

VOY and IYM conceived the study and developed the protocol and the data collection tool. CATA and AY contributed to data cleaning and interpretation of findings. AY, CATA, and MYA supported the statistical analysis plan and interpretation of results and contributed to the revision of the manuscript. CATA, AY, BKK, MBS, and MYA performed data management and statistical analysis, interpreted findings, and drafted the initial manuscript. JOP, IYM, BKK, and MBS provided methodological guidance and supervision throughout the study and reviewed the manuscript. All authors contributed to manuscript revision, read and approved the final version, and agree to be accountable for all aspects of the work.

## Acknowledgments

We would like to thank all health workers and professionals of Oda Municipal of the Eastern Region of Ghana for their involvement and support of this investigation.

## Supporting Information Captions

**S1 Table. Structural and task-related item results**. Descriptive statistics, including means and standard deviations, and correlations between individual structural/task-related work-factor items and occupational stress among health workers.

**S2 Table. Psychosocial item results**. Descriptive statistics, including means and standard deviations, and correlations between individual psychosocial work-factor items and occupational stress among health workers.

